# VERITUM: An agentic workflow for complete, reproducible, and citation-verified evidence reports on tumor variants

**DOI:** 10.64898/2026.12.06.26369774

**Authors:** Akshatha Nayak, Ilias Georgakopoulos-Soares

**Affiliations:** Division of Pharmacology and Toxicology, College of Pharmacy, The University of Texas at Austin, Dell Pediatric Research Institute, Austin, TX, USA; Department of Molecular Biosciences, The University of Texas at Austin, Austin, TX, USA

## Abstract

Large language models (LLMs) are increasingly used to write evidence reports for somatic mutations in cancer, but such reports can miss curated evidence, misstate what they cite, and change from run to run. We present VERITUM (Verified Evidence Reports for Interpreting TUMor Variants), an agentic workflow in which deterministic code queries pinned public sources in a fixed order and records each finding as a typed evidence line citing a logged tool call or a verified quote. An LLM then writes a summary that cites those evidence records, deterministic code performs rule-based validation, and finally a second LLM call verifies every sentence before release. On a held-out test set of 310 TCGA and PCAWG variants, each run three times, VERITUM’s evidence covered 99.2% of code-retrievable reference records and was identical in every run. In VERITUM, 97.9% of summary sentences were supported by their cited evidence, compared with 88.2% for a single tool-using agent and 75.8% for a multi-agent team comprising five specialists and a writer. Both baselines had access to the same tools but independently selected tool calls and generated their own evidence records. VERITUM caught every same-cancer resistance item. Its reports also included AlphaGenome scores for noncoding variants, which neither agent produced although both had the tool. Component swaps traced the team’s lower support to the evidence its agents wrote. VERITUM cost $0.019 per variant, compared with $0.024 for the single agent and $0.094 for the multi-agent team.

## 1. Introduction

Interpreting a somatic variant means gathering evidence, including expert-curated clinical evidence (CIViC; Griffith et al., 2017), somatic variant clinical annotations (ClinVar; Landrum et al., 2018), recurrence (Cancer Hotspots; Chang et al., 2018), cancer driver gene annotation (IntOGen; Martínez-Jiménez et al., 2020), drug labels, functional assays, population frequencies, predictions, and the literature. Expert curation is difficult to scale, which has motivated the use of LLMs to write variant evidence summaries, either from their own knowledge (Lin et al., 2025) or as agents that call database tools, working alone (Ferber et al., 2025; Schimmelpfennig et al., 2026) or in teams (Quidwai et al., 2026; Liu et al., 2026).

In order for these reports to be reliable, comprehensive evidence coverage is essential, as omitting clinically relevant findings, such as evidence of therapeutic resistance or drug approvals, can lead to inaccurate variant interpretation. Additionally, evidence retrieval should be consistent across independent runs for the same variant. Previous work has focused on verifying citation validity (VeriVar; Kim et al., 2026), generating summaries using evidence from curated databases (CATT; Du et al., 2026), or benchmark retrieval-augmented answers (Lin et al., 2025). None, to our knowledge, measures all three for somatic variant reports, or compares agents that choose and write their own evidence with evidence gathered and written by code.

VERITUM (Verified Evidence Reports for Interpreting TUMor Variants) divides the work between code and language models. Deterministic code retrieves and structures the evidence, an LLM generates a summary with citations supporting the corresponding evidence, and a second LLM independently verifies that each statement is supported by its cited evidence. Related ideas, including closed-world citation, deterministic rendering of retrieved facts, and rule-based labels accompanied by LLM-written rationales, have been used in general retrieval systems (Bhavsar et al., 2025; Rajendran and Singaravelu, 2026) and in VeriVar (Kim et al., 2026; Section 2). However, this design has not been evaluated in a controlled comparison for somatic variant reports. In practice, the collector calls the same tools in the same order for every variant and renders each result as a typed evidence line. Each summary sentence cites line identifiers, and the checker sees only the evidence a sentence cites, with one revision round **(Fig. 1)**. We describe this design as an agentic workflow rather than an autonomous agent (Anthropic, 2024), because the sequence of steps is fixed in code and the LLM steps generate and evaluate the summary in an evaluator-optimizer loop.

**Figure 1.**
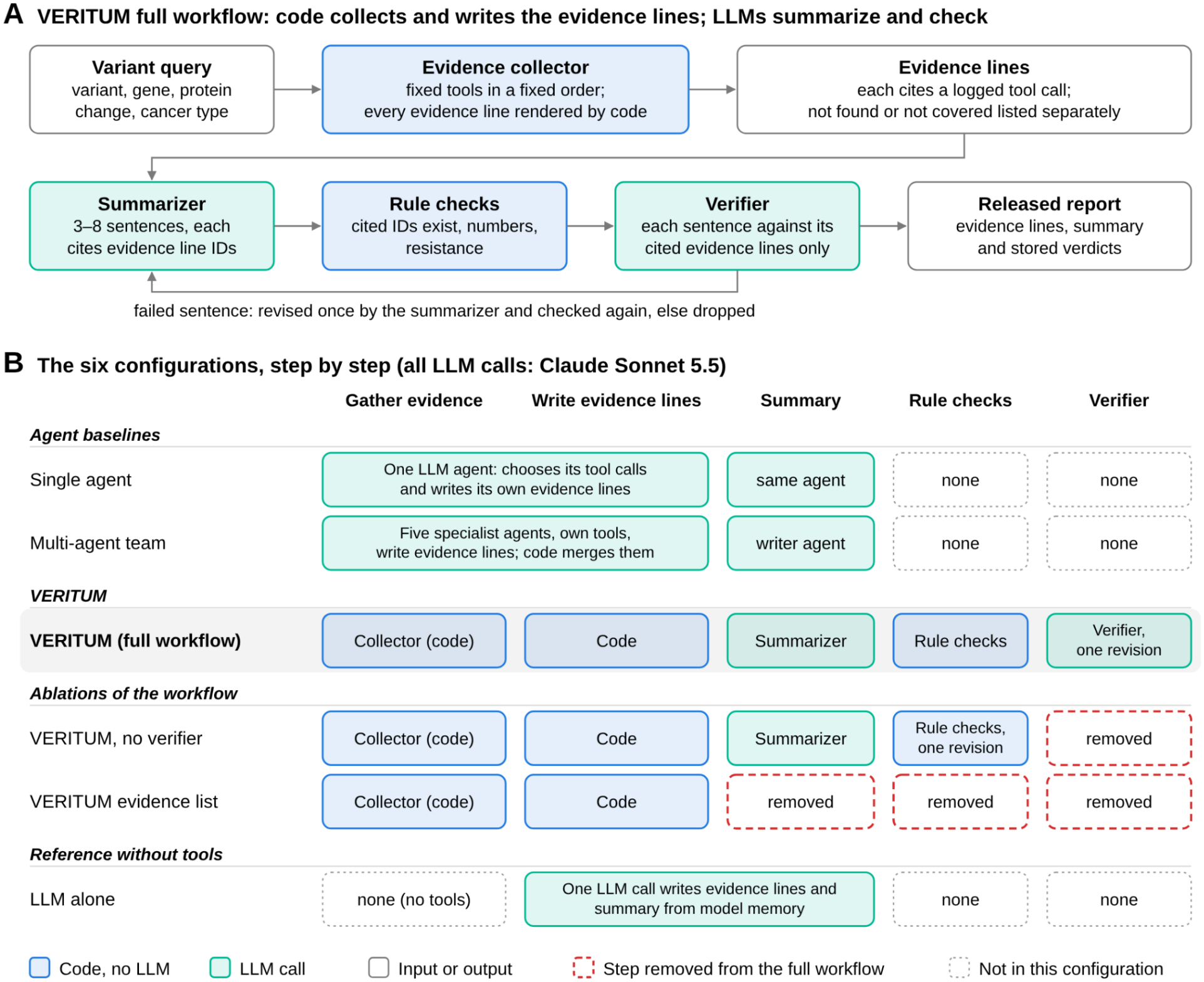
Overview of VERITUM and the compared configurations. **(A)** The full VERITUM workflow: Code collects the evidence and renders each item as a typed, cited line, an LLM writes a summary that cites line identifiers, and rule checks and a separate LLM verifier assess each sentence, with one revision round. **(B)** Steps performed by each configuration: In the agent baselines, a single agent or a team of five specialist agents selects the tool calls and writes both the evidence statements and the summary, without a checker. The two ablations, VERITUM without the verifier and the evidence list alone, omit the steps outlined in red. The LLM-alone configuration has no tool access. All LLM calls use Claude Sonnet 5.5, and the agent designs are detailed in Supplementary Figure S1.

Here, we compared six configurations on 310 sealed TCGA and PCAWG variants, with three runs each. The configurations were (1) an LLM alone, (2) a single tool-using agent, (3) a team of five specialist agents with a writer, (4) the workflow without its checker, (5) the evidence list alone, and (6) the full workflow. We report citation support under two LLM judges from different model families, completeness against frozen reference records, run-to-run stability, resistance coverage and correctness on an expert-classified set, and then swap components between the team and the workflow to locate where faithfulness is lost. Through a controlled comparison, we demonstrate that deterministic evidence collection recovers nearly all code-retrievable curated evidence with complete reproducibility across runs, whereas a single agent with access to the same tools retrieves approximately one-third of this evidence, and a team of five specialist agents achieves broader coverage but at four to five times the cost and with substantial run-to-run variability. We further demonstrate that the factual reliability of generated reports depends on how evidence records are constructed. Agent-generated evidence records introduce descriptions, contextual information, and inferences not supported by the original sources, which downstream verification fails to detect. In contrast, providing the same summary-writing model with deterministically generated evidence records achieves factual support comparable to that of VERITUM. Finally, we release an open, fixed benchmark comprising reference evidence records, prompts, evaluation outputs, and all generated reports, enabling standardized and reproducible evaluation of future systems.

## 2. Related work

### 2.1 Retrieval-grounded variant interpretation

VeriVar (Kim et al., 2026) builds a citable evidence bundle per somatic variant (CIViC, DGIdb, AlphaMissense, trials), lets the model cite only retrieved identifiers, and abstains without variant-specific evidence. It reports no citations outside the bundle, but its sentence-level support audit was approximate, and it does not measure evidence recall or stability. We compare with its published Horak-70 numbers on the same variants. VERITUM’s collector draws on a wider set of open sources than this bundle, adding ClinVar germline and somatic records, recurrence hotspots, driver-gene roles, MaveDB functional assays, gnomAD frequencies, FDA label indications and verbatim-verified literature quotes, and it covers noncoding variants with AlphaGenome scores and same-donor RNA measurements. OLIVE constrains an LLM with explicit gene-specific guidance files and summarized source data for somatic variant classification, and agrees with historical laboratory interpretations for 97.5% of 1,437 variant observations from 200 clinical cases across three runs (Tjota et al., 2026). The CIViC MCP server provides LLMs with structured access to CIViC, and with this access, GPT-5 retrieved clinical significance more accurately than it did without the server or in a web-browsing agent mode, and considerably faster than in agent mode (Schimmelpfennig et al., 2026). OncoVarAgent, an autonomous research agent, searches for therapeutic strategies for somatic variants without established guidance (Wang et al., 2026). CATT grounds germline summaries in ClinGen, ClinVar, and GenCC (Du et al., 2026). OncoVI (Carta et al., 2026) and PCGR (Nakken et al., 2018) classify or report somatic variants with rules and no LLM. We cite OncoVI’s published Horak results only, since it was not run here. LLM benchmarks and tools for variant evidence curation mostly target germline functional evidence, as in VarLitBench (Saadat and Fellay, 2026b), CGBench (Queen et al., 2025), AutoPM3 (Li et al., 2025) and related work (Saadat and Fellay, 2026a), or the clinical actionability and evidence level of cancer variants (Lin et al., 2025; Credidio et al., 2026), not complete per-variant reports.

### 2.2 Limiting what the model writes

Several systems limit the model’s control over factual content. In closed-world citation pipelines, an answer may cite only items in a session evidence table, and any other citation is rejected (Bhavsar et al., 2025). In deterministic rendering, the model only points to evidence sentences, and a program inserts them word for word (Rajendran and Singaravelu, 2026). In clinical reporting, ProtoMedAgent allows its narrating agent to describe only evidence backed by exact citations (Lopez Pellicer et al., 2026). VeriVar’s deterministic mode (Kim et al., 2026) applies rule-based labels and lets the LLM write only the rationale. VERITUM extends this principle from the answer to the evidence itself. Code writes every evidence line from a logged tool call, and the LLM only summarizes and cites those statements.

### 2.3 Agents, teams and workflows

Deterministic workflows follow predefined execution paths, whereas agents autonomously determine which tools to invoke and in what sequence (Anthropic, 2024). Recent multi-agent approaches to cancer variant interpretation have incorporated specialized agents and verification mechanisms to improve evidence extraction and synthesis. OncoCITE (Quidwai et al., 2026) extracts CIViC-style evidence from full text with verbatim quotes and a critic. TumorBoard (Liu et al., 2026) keeps a claim-evidence ledger with an adversarial critic. A GPT-4 agent given OncoKB, PubMed, and imaging tools cited guidelines correctly in about three-quarters of responses (Ferber et al., 2025). For molecular tumor boards, MEREDITH combines retrieval of literature, trials and guidelines with an LLM (Lammert et al., 2024), and a case-grounded agent agreed with about 82% of hematology tumor-board decisions (Zoller et al., 2026). GeneAgent checks its own gene-set claims against curated databases, a self-verification step close to our checker (Wang et al., 2025b). Across frameworks, information withheld or ignored between agents is among the common causes of multi-agent failure (Cemri et al., 2025). Single-agent designs also exist, such as AIVARI for germline variants (Kang et al., 2026) and ClinGeX, which composes curated skills within one agent for germline and somatic interpretation (Zheng et al., 2026). At matched compute, multi-agent teams often show no advantage over a single agent (Mohammadabadi, 2026). Evidence on fixed pipelines is mixed. In clinical data analysis, capable agents improved accuracy over a fixed pipeline by 20 to 27 percentage points (ASCENT; Ziletti et al., 2026), whereas ClawBench argues, for germline ACMG classification, that trustworthiness is a property of the pipeline architecture rather than the model (Corpas, 2026). We test this question for somatic evidence reports by giving one agent, a team, and a code-driven workflow the same tools and summary rules, and we locate the step at which faithfulness is lost.

### 2.4 Claim verification and stability

CIViC-Fact (Reisle et al., 2026) pairs cancer variant claims with sentence-level evidence from full text and shows that abstracts are often not enough. We use its CC-licensed pairs as an external test of our checker. LLM outputs vary across runs even at fixed settings (Atil et al., 2024), which motivates our stability measures. For genetic variants, GPT-4 showed nondeterminism and drift when classifying functional evidence in the literature (Aronson et al., 2024), and clinical agents vary in their actions across repeated runs (Bellibatlu et al., 2026). Stable outputs can still be systematically wrong (Riasat, 2026), so we report stability together with completeness and support. Sentence-level citation support is a known weak point of medical LLM output, with 50-90% of answers not fully supported, and sometimes contradicted, by the sources they cite (SourceCheckup; Wu et al., 2025) and only 27-41% of cited sentence pairs supported in retrieval-augmented answers (VERICITE; Ma et al., 2026). Med-V1 (Jin et al., 2026) and MedCite (Wang et al., 2025a) address automatic attribution of text that has already been written, whereas VERITUM restricts each summary sentence to typed evidence lines and verifies it against only those lines before release. LLM judges can show raw agreement that overstates chance-corrected agreement (Norman et al., 2026), can disagree with human raters on evidence support (Deka and Singh, 2026), and may share blind spots with generators from the same model family (MedJUDGE review; Li et al., 2026), which motivates our two judges from different families.

## 3. Methods

### 3.1 Evidence collector

For each GRCh38 variant and cancer type, the collector calls the same tools in a fixed order and renders each result as a typed evidence line with its source record identifier and the logged tool call it came from. No LLM is called. **Figure 2** shows the evidence sections, the tools and sources behind each, and their calling order. The releases and rules not shown in the figure are described below.

**Figure 2.**
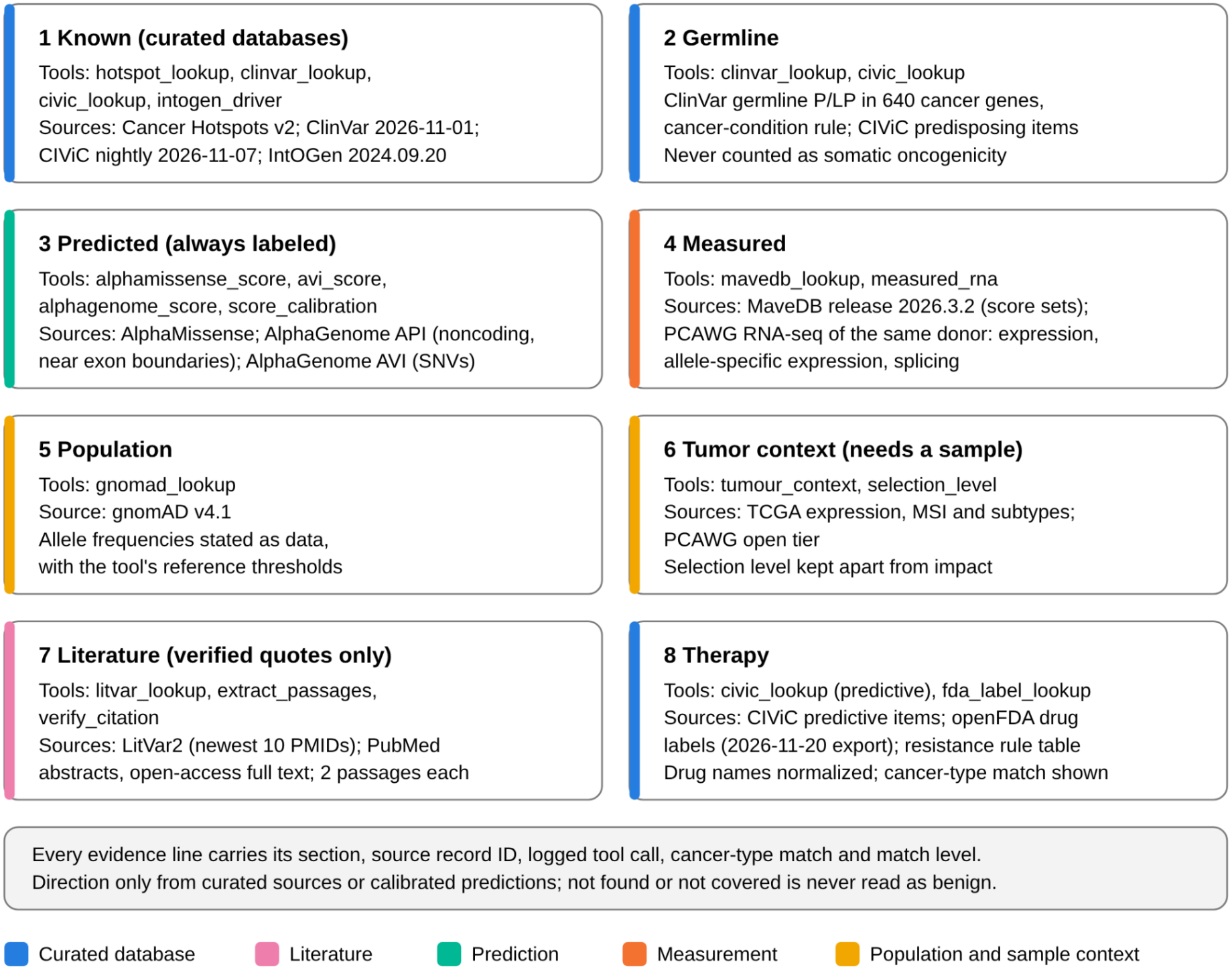
Evidence sources and tools used by the VERITUM collector. Each evidence section lists its tools and pinned sources in calling order, and colors mark the kind of evidence. Each tool result becomes one or more typed lines that cite the logged call, and a tool that finds nothing or does not apply adds a not-covered entry instead. The agent-based workflows have access to the same tools (except the RNA tool) but independently determine which tools to invoke and generate their own evidence records.

Curated evidence comes from Cancer Hotspots v2 (Chang et al., 2018), ClinVar (release 2026-11-01; Landrum et al., 2018), CIViC (nightly release of 2026-11-07; Griffith et al., 2017) and IntOGen 2024 (Martínez-Jiménez et al., 2020). CIViC items are matched to the variant at the exact, codon, exon or mutation-class level, and each line states its match level. Germline variant evidence limited to ClinVar pathogenic or likely pathogenic records in 640 cancer genes whose condition passes a cancer-condition rule. Calibrated AlphaMissense (Cheng et al., 2023) and AlphaGenome-based (Avsec et al., 2026) scores are always labeled as predictions. Measured effects come from MaveDB score sets (release 2026.3.2; Esposito et al., 2019) and, for PCAWG donors with available RNA-seq data, from the donor’s own transcriptomic profiles. These measurements cover gene expression for noncoding variants within 100 kb of a transcription start site, allele-specific expression for truncating variants and splicing for variants within 20 bp of an exon boundary. Allele frequencies from the gnomAD v4.1 exomes (Guez et al., 2026) are reported as data, without interpretation.

Tumor-specific genomic annotations summarize each tumor from its own somatic calls, reporting tumor mutational burden (nonsynonymous mutations per Mb), microsatellite instability status (the published TCGA call where available, otherwise a mutation-based call), APOBEC and CpG C>T fractions, the share of indels at homopolymers and any POLE exonuclease-domain mutation, together with the selection level of the variant’s gene relative to the sample’s mutational background. For the literature, LitVar2 (Allot et al., 2023) supplies the ten most recent PMIDs for each variant, and two passages per paper are kept only as quotations that a citation check verifies word for word. Therapy-related evidence comes from CIViC predictive items and FDA label indications or limitations of use (openFDA export) that cover the variant, with therapies normalized and each item marked for whether it matches the cancer type.

The direction of each evidence record (supporting or opposing oncogenicity) is set only from curated sources or calibrated predictions. Results that are not found or not covered are recorded in a separate list and not read as benign. Median collection time was about 8 s per variant with warm caches.

### 3.2 Summary, rule checks and verifier

The summarizer is Claude Sonnet 5.5, run with adaptive thinking at medium effort. It receives only the query, the evidence records, the list of sources that were not covered and any detected conflicts. It returns three to eight sentences as structured output, and each sentence cites the identifiers of the supporting evidence records it uses. The summarizer follows 14 written rules. For example, predictions must be stated as predictions, a number must stay attached to what its source attaches it to, same-cancer resistance must be cited when present, and both sides of a conflict must be stated.

Code then checks each sentence and the summary as a whole. For each sentence, it confirms that the cited evidence exists, checks the sentence length, requires every number to appear in the cited evidence statements at the precision shown, and enforces several of the written rules.

For the summary, it verifies that evidence records documenting therapeutic resistance in the same cancer type and any detected conflicts are cited. The verifier is a separate call to the same model at high effort. It evaluates each sentence that passes the preceding checks alongside only its cited evidence records and classifies it as supported, unsupported, contradicted, or insufficiently supported due to limited information. Under the verifier’s strict rule, a sentence is supported only if its cited evidence states everything it asserts. Sentences that fail are returned once to the summarizer with the reasons for failure. The rewritten sentences are checked again, and any sentence that still fails is dropped. Every verdict is stored in the report.

### 3.3 Experimental workflow configurations

All LLM-based configurations used Claude Sonnet 5.5 with the same summary instructions and rules 1-14 word for word, so the configurations differ in how evidence is gathered, written and checked, not in what the summary is asked to do (**Table 1**).

**Table 1.** The six configurations, showing who chooses and writes the evidence, who writes the summary and what checks it. VERITUM is underlined; the two ablations remove steps from it.

| Configuration | Evidence chosen by | Evidence records generated by | Summary generation | Checker |
|---|---|---|---|---|
| LLM alone | The model, from its own knowledge | The model | Same call | None |
| Single agent | The model, calling the collector's tools (up to 25 turns) | The model | Same call | None |
| Multi-agent team | Five specialist agents, each with its own tools (up to 25 turns each) | The specialists | A separate writer agent | None |
| VERITUM, no verifier (ablation) | Code (collector) | Code | Summarizer + rule checks | None |
| VERITUM evidence list (ablation) | Code | Code | None | None |
| VERITUM (full workflow) | Code | Code | Summarizer + rule checks | Verifier + one revision round |

The single agent is a tool-using loop given the collector’s tools (all but the PCAWG RNA tool), including eight literature tools and the FDA label tool. Both agent configurations call their tools through a shared tool server that does not include the PCAWG RNA tool, which was written for the collector. RNA evidence exists only for PCAWG donors with publicly available RNA-seq data (17 evidence records in run 1) and lies outside the code-retrievable reference records, so its absence does not affect the recall or citation-support comparisons. The multi-agent team uses a staged design, in which knowledge, literature, predictions and measurements, therapy, and tumor-context specialists run in parallel, each with its own subset of the single agent’s tools and its evidence rules. Code merges their lines (dropping duplicates by source record) and a writer agent writes the summary under rules 1-14. Both agent configurations cite logged tool call identifiers (**Fig. 1B**; designs in **Supplementary Fig. S1**). They also gather and write their own evidence, as published oncology agents typically do. Within a run, VERITUM without the verifier reuses the full workflow’s first summary, so the two differ only in the checker.

### 3.4 Evaluation sets

The variants used for report generation were sampled from publicly available TCGA MC3 calls (Ellrott et al., 2018) and PCAWG open-tier noncoding and splice calls (ICGC/TCGA Pan-Cancer Analysis of Whole Genomes Consortium, 2020), one variant per tumor, across seven strata (therapy evidence, known oncogenic or hotspot, mainly germline, in-frame indel, truncating variant in a tumor suppressor, missense VUS, and PCAWG noncoding or splice). Tumors used to develop or benchmark the agent designs in earlier work were excluded (157 patients or donors), so that no test tumor had been seen during development. The 310-variant test slice (281 TCGA, 29 PCAWG; 31 cancer types) was sealed until the analysis plan was committed. A 20-variant pilot slice and a separate 20-variant development slice were used only for tuning and go/no-go decisions and are excluded from the evaluation and all reported results.

Completeness was measured against reference records (frozen version 4). Separate benchmark code builds these records from the raw source files and shares no matching code with the collector, so the collector is not scored against its own output. Three further sets were each used for one analysis. The 70 missense variants with expert oncogenicity classes (Horak et al., 2022) were used to assess correctness (Section 4.5). ClinVar and CIViC items added after the pinned releases formed a time-held-out set for the contamination check (Section 4.9). The 398 CIViC-Fact test pairs whose source articles carry a Creative Commons license (Reisle et al., 2026) were used to test the checker (Section 4.7).

### 3.5 Measures

#### Citation support (primary)

Each summary sentence from every workflow that writes a summary was judged against exactly what it cites. For the agent workflows, the cited material is the tool output as the agent received it. For the LLM alone, it is the named sources, resolved from pinned local copies. For VERITUM with and without the verifier, it is the cited evidence statements. Code marked a sentence as unsupported if it cited nothing or if any of its citations could not be resolved. A secondary analysis excluded agent-configuration sentences whose cited record fell outside the judge’s 12,000-character view of long tool outputs.

#### Completeness (primary)

We measured recall of the reference records by source. A record counted as found when the report contained a line or citation carrying its identifier. Code-retrievable recall pools the records from CIViC, ClinVar, Cancer Hotspots, MaveDB, gnomAD and FDA labels, and it is measured on the 139 variants that have such records.

#### Stability (primary)

Across three independent runs, we computed the mean pairwise Jaccard index of the evidence records and of the cited records, as well as the share of cited records that were cited in all three runs.

#### Resistance catch rate

Each same-cancer, single-alteration resistance item had to appear as an evidence line, and no summary sentence could claim benefit from the corresponding therapy without citing it. CIViC items on complex molecular profiles (for example, “A AND B”) were analyzed separately as a conditional group.

#### Correctness

We applied a points rule based on the oncogenicity standard (Horak et al., 2022) to each configuration’s own evidence and compared the resulting classes with the expert classes. The rule was restricted to the criteria that our sources can evaluate. Because the agent configurations have no way to report that a variant was not found, absence from gnomAD (criterion OP4, which adds one supporting point toward an oncogenic class) could never be credited to them from their reports. We therefore also report a “gathered evidence” score that credits OP4 from each agent’s logged gnomAD calls.

#### Checker accuracy

We measured the agreement between the verifier and the CIViC-Fact labels. Each structured claim was rendered as a single sentence using a fixed template written before the run.

### 3.6 Sources of reduced citation support

To locate where faithfulness is lost, we ran four further analyses on saved outputs where possible. These analyses were added after the main comparison and are reported separately from it. We began by classifying every unsupported sentence from the team by its cause. To separate the effect of the evidence records from that of the checker, we then built two hybrid workflows on the 139 variants with reference records (run 1). In team + verifier, the team’s reports were passed through VERITUM’s verifier and revision round, and in collector + team writer, the collector’s records were given to the team’s writer. Because VERITUM is judged against its own evidence statements, we also checked 300 randomly selected collector evidence records, stratified by section, against the tool output that each line cites. Finally, to test whether the loss arises from choosing the records or from writing the evidence records, we built two selector workflows on the same 139 variants (run 1), in which the single agent or the team’s specialists chose the records and code wrote the evidence records.

### 3.7 Judges and statistics

Gemini (gemini-4-carbon, temperature 0) was the primary judge for all three runs, and Claude Opus 5.5 judged run 1 as a cross-family check, both with the same frozen prompt. Neither Claude model accepts a non-default temperature, so all Claude calls used the API default sampling with adaptive thinking and the stated effort level. As a pre-specified check on judge reliability, the analysis was to pause for investigation if the two judges’ citation-support rates for the full workflow differed by more than 5 percentage points, or if any stop signal differed between the judges. Differences between workflows are paired by variant, and 95% intervals were obtained from 2,000 bootstrap resamples over variants. Pooled rates are computed as ratios of sums across variants.

## 4. Results

Among the six configurations, only the designs with code-written evidence combined near-complete recall (99.2% of code-retrievable reference records), high citation support (95.9% of summary sentences supported by what they cite without the verifier and 97.9% with it, under the primary judge) and identical evidence across runs (the same evidence list in all 930 run pairs) (Table 2, Fig. 3). The single agent reported about a third of the curated evidence. The five-agent team reached most of it, but its summaries were the least supported of any tool-using configuration, its evidence varied between runs, and it cost about five times as much as VERITUM. All ten pre-set stop signals passed, and the judges’ full-workflow rates differed by 1.5 points.

**Table 2.**
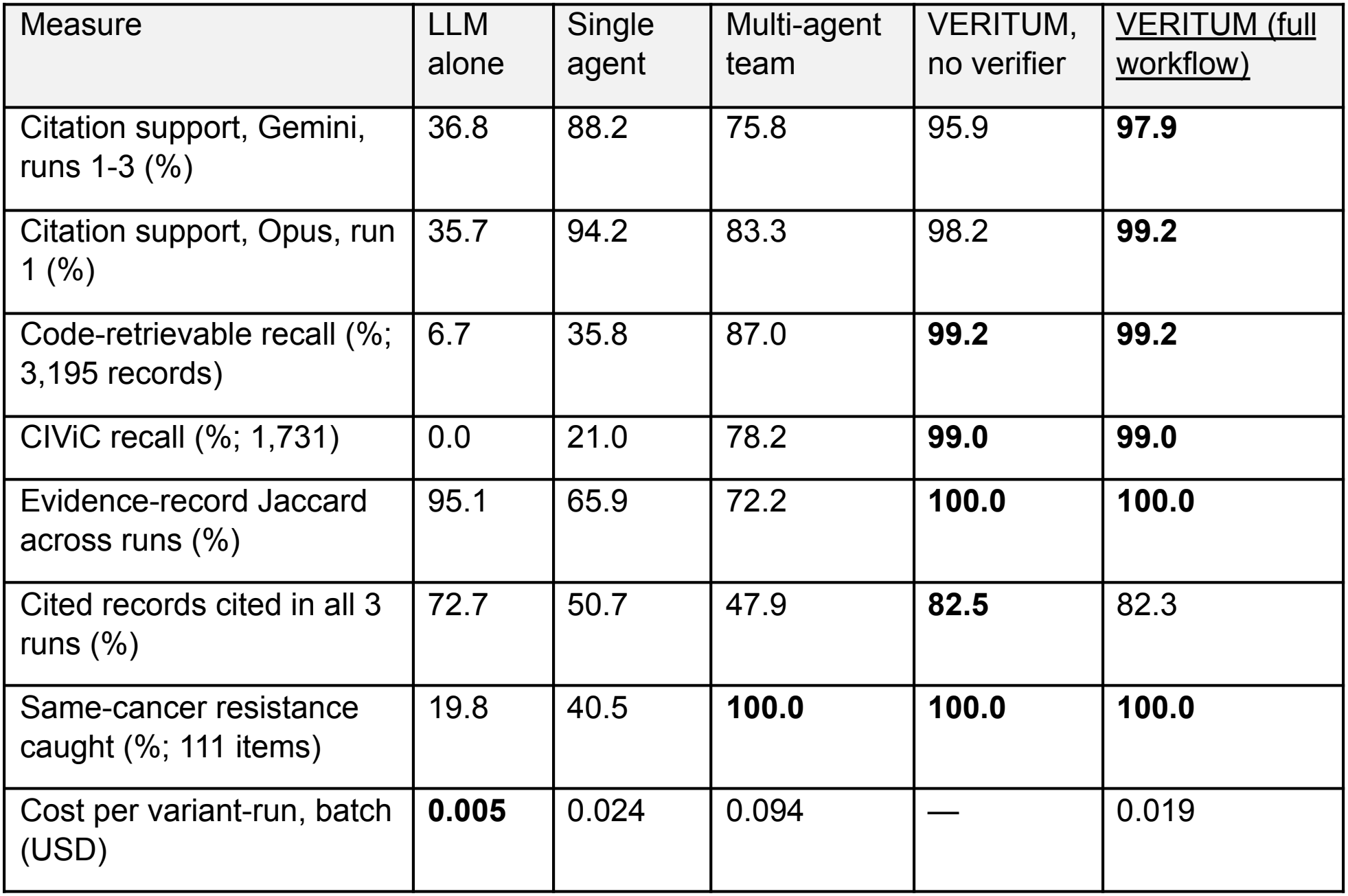
Main measures on the 310-variant test slice, three runs (930 reports per configuration). Citation support is the share of summary sentences supported by what they cite. Recall is measured on the 139 variants with code-retrievable reference records. VERITUM and its two ablations share the collector’s evidence, so their evidence measures are identical. The best value in each row is in bold (ties included).

**Figure 3.**
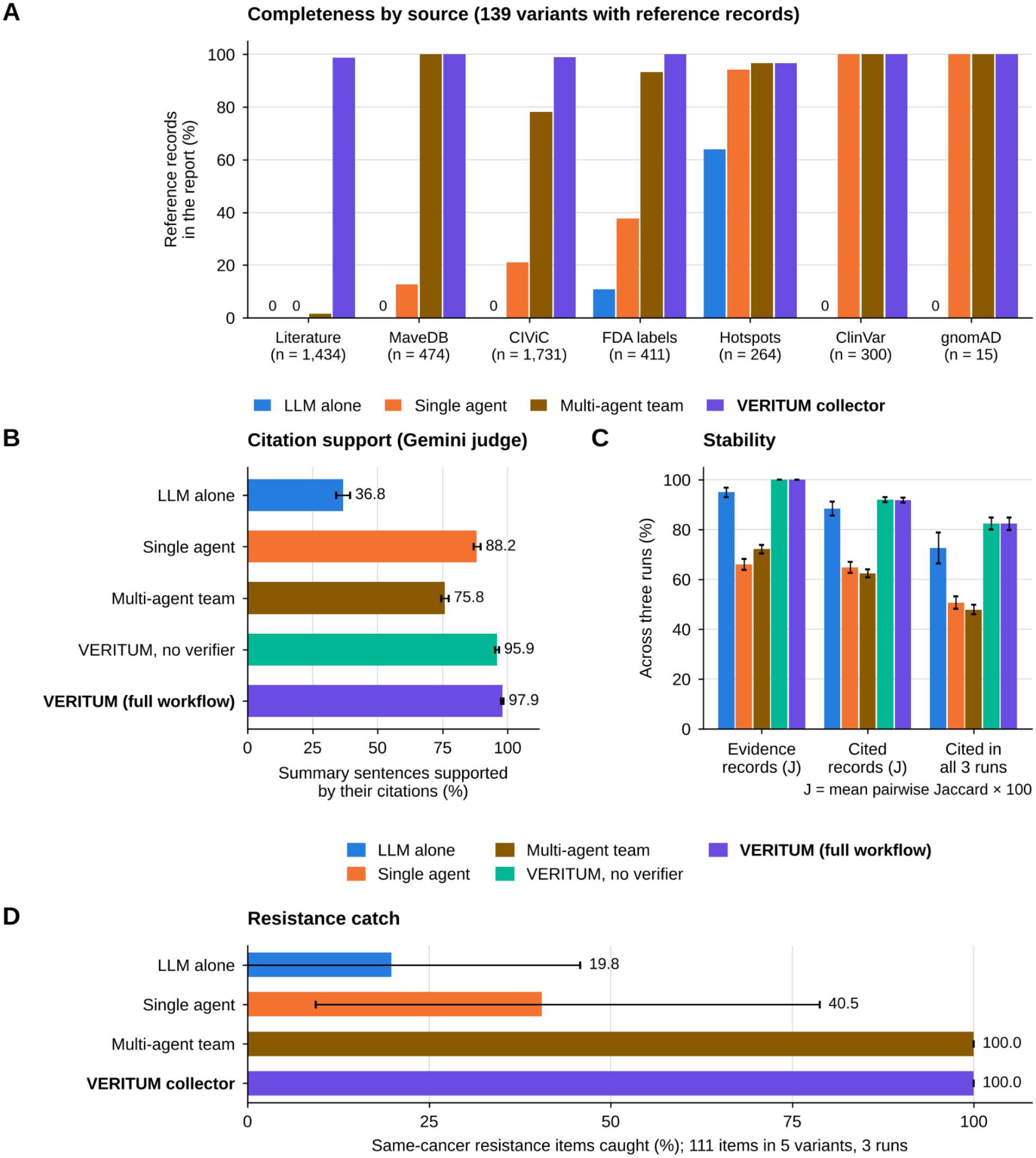
Main results on the 310-variant test slice. **(A)** Share of frozen reference records that reach the report, by source, on the 139 variants with reference records, pooled over three runs; VERITUM and its ablations share the collector’s evidence. **(B)** Share of summary sentences supported by what they cite (Gemini judge, runs 1-3; 95% bootstrap intervals over variants). **(C)** Stability across three runs: mean pairwise Jaccard of evidence records and of cited records, and the share of cited records cited in all three runs (95% intervals). **(D)** Same-cancer resistance items caught (111 items in 5 variants). Intervals are wide because there are few variants.

### 4.1 Completeness

The collector found 99.2% of the 3,195 code-retrievable reference records (**Fig. 3A**), including 99.0% of CIViC items and every FDA label match (411 of 411). The team found 87.0%, the single agent 35.8% and the LLM alone 6.7%. The team’s shortfall comes almost entirely from one variant, BRAF V600E in thyroid cancer, for which its therapy specialist reached its output limit in all three runs and lost 102 of that variant’s 489 records. Without it, the team found 99.0%, and 133 of the 139 variants had every record in all three runs. By source, the team found CIViC 78.2% (single agent 21.0%), FDA labels 93.2% (37.7%) and MaveDB 100% (12.7%), and both agents found ClinVar, gnomAD and Hotspots records at 94-100%.

Neither agent was limited by access to the evidence. The single agent called the CIViC lookup tool for every variant and stopped of its own accord after two or three turns, and none of its runs reached the 25-turn limit. Its CIViC tool outputs contained 93.4% of the reference CIViC records, but only 21.0% of these records reached its report. Dividing the work among specialists closed most of this gap between the evidence retrieved and the evidence reported. The two agents also differed in how they used the literature. The single agent never called a literature tool, whereas the team’s literature specialist made 6.5 literature calls per variant on average.

### 4.2 Citation support

Under the primary judge, 97.9% of the summary sentences written by the full workflow were supported by the evidence they cited (Fig. 3B). Support was 95.9% for VERITUM without the verifier, 88.2% for the single agent, 75.8% for the multi-agent team and 36.8% for the LLM alone. The 95% bootstrap interval of every difference from the full workflow excluded zero. The team scored 12.3 percentage points below the single agent (95% bootstrap interval 10.6 to 14.1). The secondary judge, Claude Opus 5.5, ranked the configurations in the same order on run 1, with support of 99.2%, 98.2%, 94.2%, 83.3% and 35.7%, respectively. The two judges agreed on 96.4% of run-1 sentences for the configurations other than the team and on 90.0% for the team. Where they disagreed, Gemini was usually the stricter judge (Fig. 4A).

**Figure 4.**
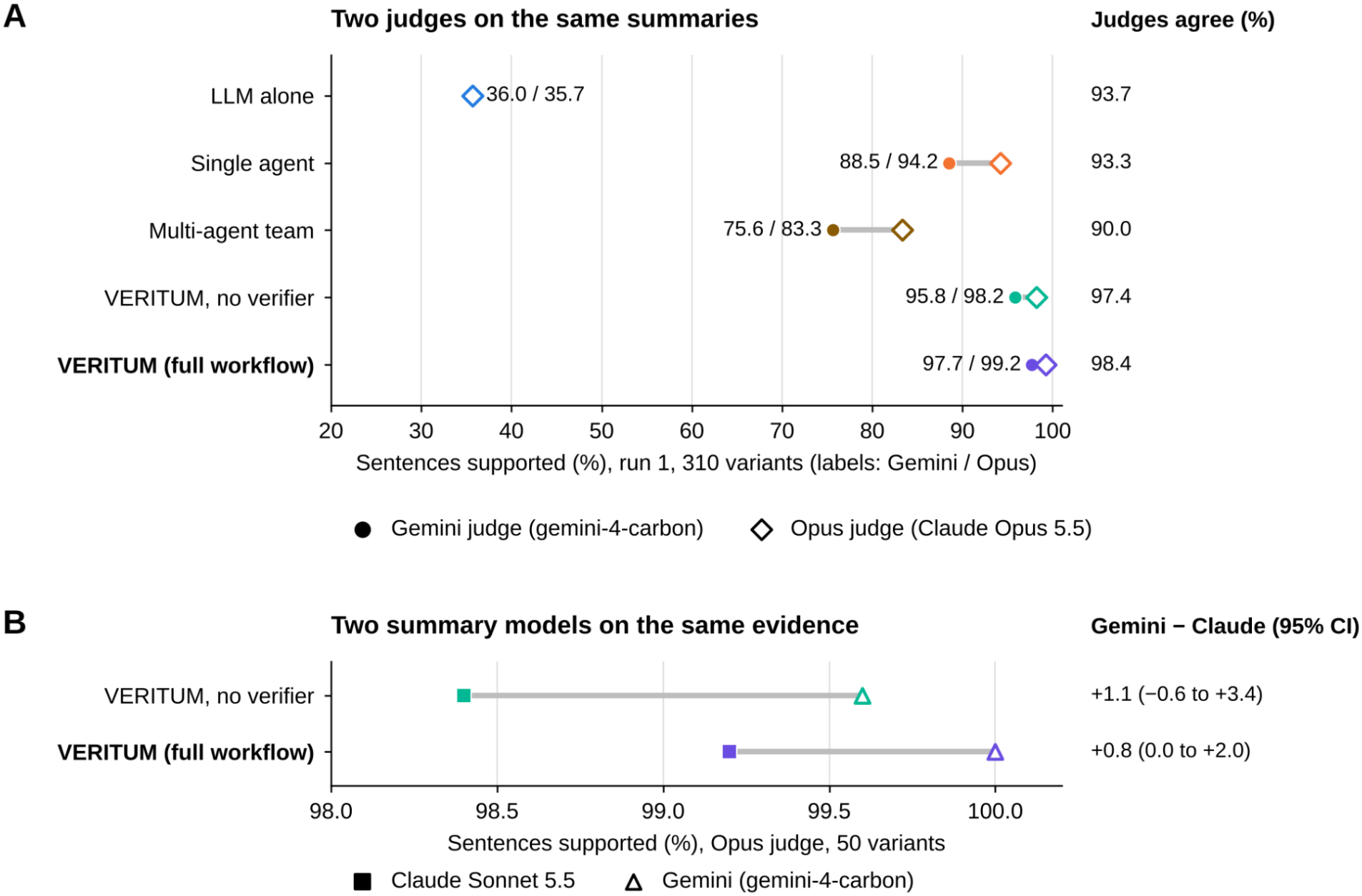
Cross-model checks. **(A)** Citation support of the same run-1 summaries of the 310 test variants under the primary judge, Gemini (gemini-4-carbon), and the secondary judge, Claude Opus 5.5, together with the share of sentences on which the two judges agree. **(B)** Citation support when two summary models, Claude Sonnet 5.5 (run 1) and Gemini (gemini-4-carbon), summarize the same collected evidence for 50 randomly drawn test variants, with both sets of summaries judged by Opus. The panel shows paired Gemini-minus-Claude differences with 95% bootstrap intervals over variants.

Because the judge saw at most 12,000 characters of each cited tool output, records in longer outputs could be cut from its view, which could penalize the agent configurations. Excluding the sentences whose cited record had been cut changed the results little. Under Opus, support rose from 83.3% to 84.7% for the team and from 94.2% to 94.4% for the single agent. The LLM alone wrote no summary sentence in 98 of its 930 summaries. The verifier rarely removed content. Full-workflow summaries retained 99.9% of the claims in the unverified first drafts and named the same number of findings (1.9 per summary) and drugs (0.8 per summary).

### 4.3 Stability

The collector’s evidence lists were identical across all 930 run pairs (**Fig. 3C**). The evidence of both agent configurations varied between runs, with a Jaccard similarity of evidence records of 0.659 for the single agent and 0.722 for the team. Of the records cited by the full workflow’s summaries, 82.3% were cited in all three runs, compared with 50.7% for the single agent and 47.9% for the team. The LLM alone appeared stable (Jaccard similarity 0.951) mainly because 84 to 86 of its 310 reports in each run contained no evidence line, and two empty lists count as identical.

### 4.4 Resistance and therapy coverage

The reference evidence contained 111 same-cancer resistance items that involve a single alteration, counted for five variants over three runs. All of them appeared as evidence lines in the configurations built on the collector and in the team’s reports, and none was contradicted by a claim of benefit (**Fig. 3D**). The single agent reported 40.5% of these items and the LLM alone 19.8%. The benchmark was not enriched for resistance evidence, and same-cancer resistance items occurred in only five test variants (15 reports per configuration). This result therefore shows that the workflow retained the resistance evidence for these variants, but it does not estimate how often resistance evidence is retained in general. The workflow presented all six conditional resistance items, which require two alterations together, with their condition. Summaries condense the evidence, with about 0.43 sentences per evidence line, and about 64% of lines were cited. Full-workflow summaries cited 42 of 48 same-cancer resistance lines, 84 of 102 same-cancer FDA approval lines, every conflict and about 98% of germline lines. All lines remain in the report below the summary.

### 4.5 Correctness on the Horak set

We applied the points rule to the evidence of each configuration. With the collector’s evidence, the rule agreed with the expert class for 38 of the 70 variants, which corresponds to 54.3% agreement on five classes and 71.4% on three classes. When only what the agents wrote was counted, the rule agreed for 32 variants with the single agent’s evidence and for 27 with the team’s evidence, because neither agent ever recorded that a variant was absent from gnomAD. When absence from gnomAD was credited from the agents’ own logged lookups, both agents reached 36 (**Table 3**). AlphaMissense alone agreed for 31 variants and the LLM alone for 30. We also compared VERITUM with VeriVar (Kim et al., 2026) because it is the closest prior system for somatic variant reports and the only one that reports results on these 70 variants against the same expert classes with a comparable accuracy measure. The published rule configuration of VeriVar reached 65.7% three-class agreement, compared with 71.4% for the collector. Most of the collector’s misses were under-calls (26 variants). Of these, 21 lacked points from functional studies (OS2) and functional domains (OM1), two criteria that our sources cannot supply. OncoVI reports 81% three-class accuracy on 93 Horak variants (Carta et al., 2026), but on a different set of variants and with a different mix of sources.

**Table 3.** Horak correctness on 70 variants, measured as agreement with the expert five-class oncogenicity class. The Evidence reported column scores the evidence written in each report, and the Evidence gathered column also credits absence from gnomAD (OP4) when the configuration’s logged lookups show it. VeriVar was not rerun here, and its published rule configuration reports only three-class agreement on the same 70 variants and expert classes (65.7%, compared with 71.4% for the VERITUM collector), so it is not included in the table. The best value in each column is in bold.

| Configuration | Evidence reported | Evidence gathered (OP4 from logged gnomAD lookups) |
|---|---|---|
| VERITUM collector | **38 (54.3%)** | **38 (54.3%)** |
| Single agent | 32 (45.7%) | 36 (51.4%) |
| Multi-agent team | 27 (38.6%) | 36 (51.4%) |
| LLM alone | 30 (42.9%) | - (no tool calls) |
| AlphaMissense alone | 31 (44.3%) | - |

### 4.6 Why agent-written reports lose support

Because the team retrieved nearly all of the reference evidence, its lower citation support must arise from how its evidence was written or checked. We used four analyses to locate the source of this loss.

#### Causes

Of the team’s unsupported sentences, 92.0% under Gemini and 89.5% under Opus added words that no cited source states. These additions included descriptions of a score such as “small” or “low”, the cancer type or cohort of a study, expanded abbreviations and inferences. A further 7% to 10% cited records that had been cut from the judge’s view, and fewer than 1% cited a wrong or garbled record. In a random sample of 30 classified sentences, 26 contained added words, and in 18 of these the added words were already present in the specialist’s evidence line, so the writer had only carried them over.

#### Component swaps (Table 4)

Adding VERITUM’s verifier to the team barely improved its citation support under Gemini, from 74.8% for the team alone to 75.6% for the team with the verifier. The verifier checks each sentence against the team’s own evidence lines, which already contain the added words. When the team’s writer was given the collector’s lines instead (the collector + team writer hybrid), support rose to 93.6%, close to the 95.3% of VERITUM’s summarizer without the verifier. Under Opus, these two configurations reached 97.7% and 97.9% (paired difference -0.3 points, *p* = 0.65), and under Gemini the paired difference was -1.7 points (*p* = 0.09), so neither judge found a significant difference between the two configurations.

**Table 4.** Citation support (%) of the component swaps on the 139 variants with reference records in run 1. The best value in each column is in bold.

| Configuration | Evidence lines written by | Summary writer | Checker | Gemini | Opus |
|---|---|---|---|---|---|
| Multi-agent team | Agents | Team's writer | None | 74.8 | 80.3 |
| Team + verifier | Agents | Team's writer | VERITUM verifier | 75.6 | 81.1 |
| Collector + team writer | Code | Team's writer | None | 93.6 | 97.7 |
| VERITUM, no verifier | Code | VERITUM summarizer | Rule checks | 95.3 | 97.9 |
| VERITUM (full workflow) | Code | VERITUM summarizer | Verifier | **97.3** | **99.0** |

#### Citation support of the collector’s lines

VERITUM, its ablation without the verifier and the collector + team writer hybrid are all judged against the collector’s lines. We therefore checked 300 randomly drawn collector lines against the tool output that each line cites. Opus judged 70.0% of these lines supported and Gemini 59.0%. Among the 214 lines whose tool output fit within the judge’s view, Opus judged 85.5% supported and Gemini 75.7%. Every line that Opus did not support was explained either by this size limit (59 lines) or by a line that draws on two logged calls but cites only one of them (31 lines), such as a calibrated score that repeats the raw score from the scoring call. No line stated anything that was absent from the logged tool calls of its report.

#### Separating record selection from line writing

In the main comparison, the single agent and the multi-agent team both chose the records and wrote their own evidence lines, as published oncology agents typically do. To test whether the loss arises from choosing the records or from writing the lines, two selector configurations (Section 3.6) kept each agent design for choosing the records but had code write the lines, which VERITUM’s summarizer and verifier then used. We compared these configurations with VERITUM’s full workflow and with the original agent configurations. On the 139 variants with reference records in run 1, citation support under Opus was 99.6% for the single-agent selector and 99.3% for the team selector (97.8% and 96.9% under Gemini). Neither selector differed from VERITUM’s full workflow, which reached 99.0% under Opus and 97.3% under Gemini (all paired *p* >= 0.11). The single-agent selector scored 6.4 percentage points above the single agent (9.2 points under Gemini), and the team selector scored 19.0 points above the multi-agent team (22.1 points under Gemini). Both differences had *p* < 0.001. Choosing still mattered for coverage. The single-agent selector covered 78.3% of the code-retrievable reference records because it missed records in long tool outputs. The team selector covered 99.1%, close to the 99.2% of VERITUM’s collector, but it reported fewer literature lines than the collector (466 compared with 696). The team selector cost $0.133 per variant, compared with $0.025 for VERITUM’s full workflow on the same variants. Each selector was run once, so its stability was not measured.

### 4.7 Verifier rejection of altered claims on CIViC-Fact

We used CIViC-Fact to test whether the verifier rejects claims that misstate their evidence. The verifier rejected all 284 altered or unsupported claims. It accepted only 3 of the 114 true claims (2.6%), and this low acceptance most likely reflects how the benchmark was adapted. Each claim was rendered from CIViC’s curated fields, which often include details that the paired excerpt does not state, most often the disease name (cited in 65% of the verifier’s reasons), the therapy (50%) and the variant origin (48%). The adaptation therefore tests whether the verifier rejects altered claims, but not whether it accepts true ones. Acceptance is better shown within VERITUM, where each sentence is checked against the evidence lines it cites. There, the verifier retained 99.9% of the claims in the first drafts, and both judges found most of the final sentences supported (Section 4.2).

### 4.8 Robustness, contamination and cost

When Gemini replaced Claude Sonnet 5.5 as the summary model on 50 randomly drawn test variants, with Opus as the judge, full-workflow citation support was 100%, compared with 99.2% for Claude (difference +0.8 points, 95% bootstrap interval 0.0 to +2.0). The results therefore do not appear to depend on a single summary model (**Fig. 4B**). Two of the 50 Gemini summaries came back empty because they reached the output-token limit. A probe without tools on 485 items added after the pinned releases showed no sign that the model had memorized individual items, although it cannot rule this out. Only one time-held-out item could be graded, PIK3CA R38C (Likely oncogenic), and the workflow matched its class. Collection took about 8 s per variant. Per variant and run, the full workflow cost $0.019, the single agent $0.024 with 10.1 tool calls and the team $0.094 with 19.7 tool calls. Judging with Gemini cost $0.0093 per summary.

### 4.9 Evidence beyond the reference records and an example report

Figure 5 shows one released report in full detail. In run 1 the collector wrote 3,718 lines for the 310 variants. Of these, 698 were verified literature quotes in 92 variants, and 696 of them cite one of 435 PMIDs that are not among the CIViC references. Others were 485 AlphaGenome lines, 228 AVI lines, 158 MaveDB lines, and 17 RNA-seq measurements from the same PCAWG donor. Neither agent configuration produced an AlphaGenome score for a noncoding variant, although both had the AlphaGenome tool. Same-donor RNA measurements appear only in VERITUM reports because, by design, the agent configurations were not given the RNA tool (Section 3.3).

**Figure 5.**
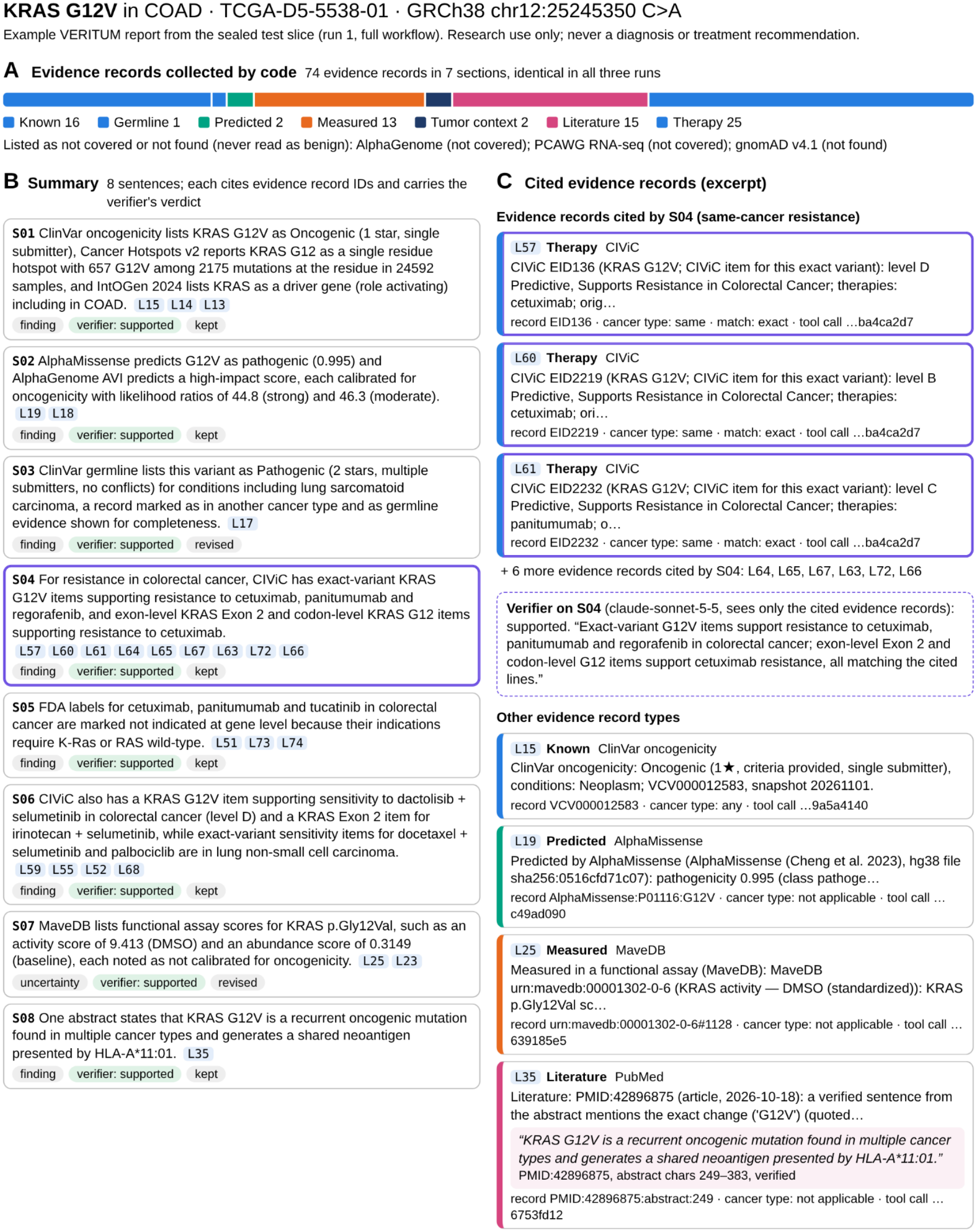
Example of released report for KRAS G12V in colon adenocarcinoma. The report was produced by the VERITUM full workflow for sample TCGA-D5-5538-01 in run 1 of the held-out test set. The figure is a layout from the saved report file, not a screenshot of the report viewer. Report content, including the evidence records, summary sentences, verifier verdicts and the verifier’s reason, is reproduced verbatim, and long lines are shortened with an ellipsis. Panel headings, section colors and the choice of lines shown were added for the figure. **(A)** The 74 evidence records are grouped by section, with colors marking the evidence type, together with the sources listed as not covered or not found. **(B)** The eight summary sentences, each shown with its cited line IDs, sentence kind, verifier verdict and resulting action. Two sentences were revised in the revision round. **(C)** Excerpt of the cited lines, showing three of the nine lines behind sentence S04 (same-cancer resistance to anti-EGFR antibodies), the verifier’s reason for S04, and one line each of the known, predicted, measured and literature types, the last with its verified quotation. The figure shows the evidence that the report lists and is not a diagnosis or a treatment recommendation.

## 5. Discussion

Our main finding in this study is that faithful, complete and reproducible variant evidence reports depend on code writing the evidence, not on which model or how many agents are involved. This contrasts with recent oncology systems in which LLM agents, alone or in teams, both gather and write the evidence (Ferber et al., 2025; Liu et al., 2026; Quidwai et al., 2026). A single agent with the full tool set reported approximately a third of the curated evidence it could reach. In contrast, a team of five specialists retrieved the vast majority of available evidence. Therefore, more agents do solve the retrieval problem. However, the team’s reports were the least faithful of the tool-using workflows, varied between runs, and cost about five times as much as VERITUM. Run-to-run variation of this kind has also been reported for LLMs reviewing the genetic literature and for clinical agents (Aronson et al., 2024; Bellibatlu et al., 2026), even under nominally deterministic settings (Atil et al., 2024).

Our component-swapping experiments identified the primary source of reduced factual fidelity in agent-based workflows. The loss happens when agents turn tool outputs into evidence records, describing scores, borrowing context from a study, expanding abbreviations and drawing inferences that the record does not state. Similar unsupported additions have been reported when LLMs cite medical sources (Wu et al., 2025; Ma et al., 2026), and the exchange of information between agents is a recognized failure point of multi-agent systems (Cemri et al., 2025). Once those words are in the evidence, a checker that compares sentences with the evidence cannot see them, which is why VERITUM’s verifier left the team’s reports almost unchanged. Given lines rendered by code, the same team writer was nearly as faithful as VERITUM’s own summarizer. Likewise, when agents only chose the records and code wrote the evidence records, both the single agent and the team reached VERITUM’s citation support (Section 4.6). This division of labor resembles evidence-bound repair methods in which a model locates the relevant evidence and deterministic code writes the text (Rajendran and Singaravelu, 2026). We tested one single-agent loop and one staged team rather than the full range of multi-agent architectures, but because the loss lies in who writes the evidence records rather than in how the agents are organized, we expect the same pattern in other designs. The verifier in VERITUM therefore serves as a safety layer on top of faithful evidence. It adds about 2 points (1 under the second judge) and catches sentences that go beyond their records, but it cannot make unfaithful evidence faithful. These results support predefined workflows over autonomous agents for tasks whose steps are known in advance (Anthropic, 2024).

The design also makes each report auditable. Every evidence record points to a logged tool call and a pinned source release, every summary sentence points to evidence records, and every checker verdict is stored. A reader can trace any sentence to its sources, and the full evidence list stays below the summary, so what the summary leaves out is still shown. Citation-grounded systems for variant interpretation share this aim (Du et al., 2026; Kim et al., 2026). VERITUM adds a stored record of every tool call and verdict, so that each citation can be checked against the source output it rests on. Recording “not found” and “not covered” explicitly matters in practice, since the agents never wrote that a variant was absent from gnomAD and so lost a correctness criterion until their logged lookups were counted. VERITUM’s scope is deliberately focused. Like other open reporting tools (Nakken et al., 2018; Schimmelpfennig et al., 2026), it draws only on open sources (not OncoKB or COSMIC), so every report can be rebuilt and shared from pinned public releases, and licensed knowledge bases could be added as further collector tools where their terms allow.

Several directions follow from these results. Most of the collector’s under-calls on the Horak set (Horak et al., 2022) lacked points from functional studies and functional domains, which additional sources such as curated protein domain annotations and further functional assay data could supply. Measured evidence is currently limited to PCAWG donors with open RNA-seq data, and the same approach could draw on matched transcriptomes from other cohorts or from a patient’s own sequencing. Comparing VERITUM with further agent architectures, such as hierarchical or debate-based teams, would further test whether the loss of citation support from agent-written evidence lines holds across designs. Finally, an evaluation with clinical variant scientists would show whether VERITUM reports shorten variant review and whether reviewers find them suitable for use in molecular tumor boards.

## Conclusion

VERITUM combines evidence records generated by deterministic code from version-pinned public sources with an LLM-generated summary that cites these records and a sentence-level verification mechanism. On 310 tumor variants, its evidence covered 99.2% of the code-retrievable reference records and was identical in all three runs. 97.9% of its summary sentences were supported by what they cite, against 88.2% for a single agent and 75.8% for a multi-agent team with the same tools. It caught every same-cancer resistance item. Because the collector calls every tool, its reports also included AlphaGenome scores for noncoding variants, which neither agent configuration produced although both had the tool, and, for PCAWG donors, RNA measurements from the same donor. Every sentence traces to the lines it cites and every line to a logged tool call or a verified quote, at $0.019 per variant, compared with $0.024 for the single agent and $0.094 for the multi-agent configuration.

## Data availability

Code is available at https://github.com/Georgakopoulos-Soares-lab/veritum. All source data are public, and they are not redistributed where their terms do not allow it. They comprise TCGA MC3 and PCAWG open-tier calls, CIViC (CC0), ClinVar, Cancer Hotspots, IntOGen (CC0), MaveDB (per-score-set licenses), gnomAD, openFDA drug labels, AlphaMissense and LitVar2/PubMed. AlphaGenome outputs are shared under the AlphaGenome terms of use. CIViC-Fact pairs are used only where they are CC-licensed, and they are attributed. The Horak variants are cited (Horak et al., 2022), but their supplementary data are not redistributed.

## Acknowledgments

We thank the CIViC, ClinVar, Cancer Hotspots, IntOGen, MaveDB, gnomAD, and openFDA teams and the TCGA and PCAWG consortia and participants.

## Author contributions

A.N. and I.G.S. jointly conceived the study. A.N. and I.G.S. designed the VERITUM workflow and the evaluation. A.N. curated the benchmark variants and reference evidence, implemented the software, ran the evaluations and statistical analyses, made the figures, and interpreted the results. A.N. and I.G.S. wrote the manuscript. I.G.S. acquired funding and supervised the project.

## Supplementary Figures

**Supplementary Figure S1.**
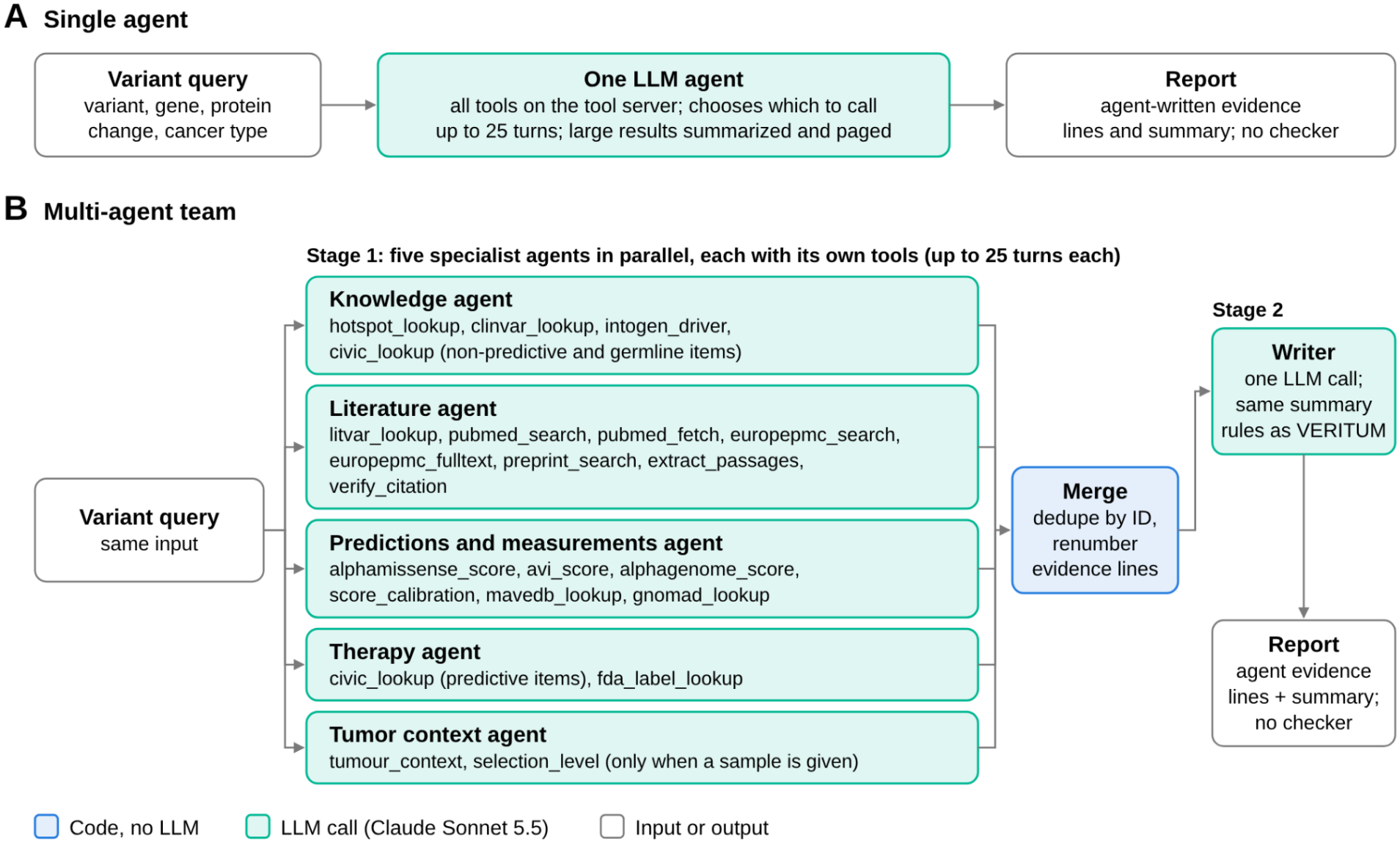
Designs of the agent configurations. **(A)** Single agent: One agent with access to all of the collector’s tools except the PCAWG RNA tool chooses its own tool calls, writes evidence lines that cite those calls and then writes the summary. The agent may take up to 25 turns, and large tool results are summarized and returned in pages. **(B)** Multi-agent team: In the first stage, five specialist agents run in parallel, each with the tools listed for it and up to 25 turns, and each writes evidence lines that cite its own tool calls. Code then merges these lines, removes duplicates by source record ID and renumbers them. In the second stage, a writer agent writes the summary under the same summary rules as VERITUM. Neither agent configuration includes a verifier.

